# Clinical and Gut–Vaginal Microbiome Responses to a Multi-Ingredient Postbiotic-Containing Supplement in Perimenopausal Women: A Randomized, Double-Blind, Placebo-Controlled Trial

**DOI:** 10.64898/2026.12.22.26371269

**Authors:** Tanmaya Madhvacharyula, Omkara Sai Kiran Pala, Teodora Nicola, Kara Siedman, Ajay Ashok, YouFeng Yang, Amit Gaggar, Namasivayam Ambalavanan, Charitharth Vivek Lal

**Affiliations:** Able Biolabs, Dallas, TX, USA; Department of Pediatrics, University of Alabama at Birmingham, Birmingham, AL, USA; Schepens Eye Research Institute of Massachusetts Eye and Ear, Harvard University, Boston, MA, USA; Department of Medicine, University of Alabama at Birmingham, Birmingham, AL, USA; Program in Lung Biology, University of Alabama at Birmingham, Birmingham, AL, USA; Bill Harbert Institute for Innovation and Entrepreneurship, University of Alabama at Birmingham, Birmingham, AL, USA

**Keywords:** Perimenopause, Postbiotics, Lactiplantibacillus plantarum, Greene Climacteric Scale, Menopause-related quality of life, Gut microbiome, Vaginal microbiome, Lactobacillus crispatus, Randomized controlled trial

## Abstract

**Background:** The menopausal transition is associated with changes in endocrine function, symptom burden, and quality of life. Emerging evidence also suggests relationships between reproductive aging and the intestinal and vaginal microbiomes. However, clinical studies evaluating perimenopausal symptoms alongside longitudinal changes in both microbial ecosystems remain limited.

**Methods:** In this four-week, randomized, double-blind, placebo-controlled trial, 86 women aged 35–55 years were randomized to receive a multi-ingredient formulation containing heat-inactivated *Lactiplantibacillus plantarum* RSB11, botanical extracts, and micronutrients (resW; n = 43) or matching placebo (n = 43). Clinical analyses included 80 participants (40 per group). Changes in climacteric symptoms and menopause-related quality of life were assessed using modified Greene Climacteric Scale (GCS) and Cervantes questionnaire-derived operational scores. An exploratory substudy evaluated paired stool and vaginal microbiome profiles in 20 participants using shotgun metagenomic sequencing. Between-group changes were assessed using baseline-adjusted analysis of covariance.

**Results:** Compared with placebo, resW was associated with greater reductions in Cervantes (adjusted difference, −8.43 points; 95% CI, −12.99 to −3.87; p = 0.000425) and GCS total scores (−4.52 points; 95% CI, −8.22 to −0.81; p = 0.0176). All four Cervantes domains showed significant differences after false-discovery-rate correction, whereas only the GCS sexual domain remained significant after adjustment. In the exploratory microbiome substudy, resW was associated with increased gut Shannon diversity (adjusted difference, +1.200; p = 0.00162), increased butyrate-associated functional capacity (p < 0.001), and reduced β-glucuronidase-associated capacity (p < 0.001). Vaginal Shannon diversity decreased (adjusted difference, −0.611; p = 0.00418), accompanied by increased relative abundance of total *Lactobacillus* and *L. crispatus* (both p < 0.001). Exploratory clinical–microbiome correlations did not remain significant after correction for multiple comparisons.

**Conclusions:** Four weeks of supplementation with the multi-ingredient formulation was associated with improvements in patient-reported perimenopausal outcomes and distinct changes in intestinal and vaginal microbial communities. These preliminary findings warrant confirmation in larger trials using standardized clinical measures and complementary physiological assessments.

## 1. Introduction

The menopausal transition is characterized by substantial changes in ovarian endocrine function, accompanied by a heterogeneous constellation of vasomotor, psychological, somatic, and genitourinary symptoms. Fluctuations in circulating estradiol and progesterone occur alongside changes in sleep, mood, cognition, and overall quality of life. Although ovarian hormone dynamics are central to the menopausal transition, symptom expression is influenced by multiple interacting physiological systems. This complexity has prompted growing interest in mechanisms extending beyond the reproductive endocrine axis, including interactions among the intestinal microbiota, microbial metabolites, immune signaling, and neuroendocrine function [1,2].

The gastrointestinal microbiome represents a potential interface between endocrine physiology and systemic metabolic regulation. Studies have identified differences in gut microbial composition and functional profiles associated with menopausal status, suggesting that reproductive aging may coincide with changes in host–microbial interactions. In a large observational cohort, Peters et al. reported differences in gut microbiome composition and estrogen-related microbial functional pathways between premenopausal and postmenopausal women [3]. These findings support a relationship between menopausal status and microbial ecology, although the directionality and physiological significance of these associations remain incompletely understood.

One pathway of particular interest is the *estrobolome*, broadly referring to intestinal microbial genes and activities involved in estrogen metabolism. Estrogens undergo hepatic conjugation and subsequent biliary or urinary elimination. Within the intestine, microbial enzymes, including β-glucuronidases, can hydrolyze estrogen glucuronides, potentially influencing the availability of unconjugated compounds for enterohepatic recirculation [4,12]. The biological consequences of this activity are context dependent and may vary according to substrate availability, enzyme specificity, intestinal conditions, and endogenous ovarian hormone production. Consequently, alterations in microbial β-glucuronidase capacity cannot be interpreted independently as evidence of improved or impaired estrogen homeostasis. Nevertheless, this pathway provides a biologically plausible basis for investigating relationships between microbial functional potential and endocrine physiology during the menopausal transition.

Microbial metabolism may also intersect with processes relevant to neurobehavioral symptoms. Short-chain fatty acids, particularly acetate, propionate, and butyrate, are products of bacterial fermentation that participate in intestinal epithelial metabolism, immune regulation, and host signaling. Butyrate serves as an important energy substrate for colonocytes and can influence cellular functions through mechanisms involving G-protein-coupled receptors and histone deacetylase inhibition [5]. More broadly, the microbiota–gut–brain axis encompasses neural, endocrine, metabolic, and immune routes of communication between intestinal microorganisms and the central nervous system [6]. Although these pathways provide a mechanistic rationale for examining microbiome-associated changes alongside psychological and somatic symptoms, direct evidence linking specific microbial alterations to symptomatic improvement during perimenopause remains limited.

The vaginal microbiome represents a second microbial ecosystem closely associated with reproductive endocrine physiology. Vaginal microbial communities are frequently characterized by the predominance of individual *Lactobacillus* species, including *Lactobacillus crispatus*, *L. iners*, *L. gasseri*, and *L. jensenii*. These community configurations differ in their metabolic properties and associations with the vaginal environment [7]. Estrogen-dependent changes in vaginal epithelial maturation and glycogen availability may influence microbial community composition across reproductive aging. In particular, *L. crispatus*-dominated communities are commonly associated with lactate-rich vaginal environments, although microbial composition alone does not establish vaginal health or clinical protection. Importantly, ecological diversity has different implications across body sites: whereas greater gut microbial diversity is often examined as a potential marker of ecological resilience, lower vaginal diversity may reflect predominance by a single *Lactobacillus* species [8].

These observations raise the possibility that endocrine transition, intestinal microbial metabolism, and vaginal microbial ecology may be interconnected components of women’s health. However, much of the available evidence is observational or restricted to individual biological compartments. Relatively few intervention studies have simultaneously examined perimenopausal symptom outcomes and longitudinal changes in both intestinal and vaginal microbiomes. Evaluating these outcomes within a randomized clinical trial may help establish whether changes in symptom burden coincide with measurable microbial responses and identify biological relationships warranting direct mechanistic investigation.

Postbiotic-containing nutritional formulations offer one approach to investigating these relationships. Postbiotics comprise preparations of inanimate microorganisms and/or their components that confer a health benefit on the host, as defined by the International Scientific Association for Probiotics and Prebiotics [9]. Proposed mechanisms include interactions with the resident microbiota, epithelial barriers, immune pathways, and host metabolic signaling. These effects are preparation-specific, however, and evidence obtained from individual microbial strains or ingredients cannot automatically be extrapolated to complex finished-product formulations. Combining a postbiotic preparation with botanical and micronutrient constituents may offer a means of addressing multiple physiological processes relevant to perimenopausal health, although the clinical effects of such combinations require evaluation in controlled studies.

The present randomized, double-blind, placebo-controlled trial investigated the effects of a multi-ingredient formulation containing heat-inactivated *Lactiplantibacillus plantarum* RSB11, botanical extracts, and selected micronutrients on perimenopausal symptom outcomes over four weeks. Changes in climacteric symptom burden and menopause-related quality of life were assessed in 80 women, while an exploratory substudy evaluated paired intestinal and vaginal microbiome profiles in 20 participants. In addition to characterizing clinical outcomes, the study examined microbial diversity, taxonomic composition, and functional metrics associated with butyrate metabolism and β-glucuronidase capacity. By integrating patient-reported outcomes with longitudinal assessments of two distinct microbial ecosystems, this investigation aimed to characterize the clinical and microbiome responses to the formulation and explore potential biological relationships relevant to the perimenopausal transition.

## 2. Materials and Methods

### 2.1. Study Design and Ethical Oversight

RESW101 was a prospective, four-week, decentralized, randomized, double-blind, placebo-controlled, parallel-group clinical trial evaluating the effects of a multi-ingredient, postbiotic-based nutritional formulation on climacteric symptoms and menopause-related quality of life in perimenopausal women. The study was sponsored by Able Biolabs LLC and conducted under protocol RESW101 (Version 1.0, January 26, 2026).

A total of 95 women were assessed for eligibility, of whom nine were excluded during screening. The remaining 86 participants were randomized in a 1:1 ratio to receive either the investigational formulation (resW; n = 43) or matching placebo (n = 43) for 28 days. Six participants subsequently withdrew because of protocol noncompliance, leaving 80 participants (40 per group) in the clinical analyses. The primary outcomes were changes in modified Greene Climacteric Scale (GCS) and Cervantes questionnaire-derived operational total scores from baseline to week 4. Secondary and exploratory assessments included gut and vaginal microbiome composition, microbial diversity, vaginal pH, participant-reported experiences, treatment adherence, and safety. A subset of 20 participants (10 per group) contributed paired stool and vaginal microbiome specimens at baseline and week 4.

The trial was conducted remotely using an electronic data-capture (EDC) system for screening, electronic informed consent, questionnaire administration, adherence monitoring, and adverse-event reporting. Assessments were scheduled during screening (days −7 to 0), at baseline (day 0), at week 2 (±3 days), and at week 4 (±3 days). Participants completed clinical assessments electronically, while those enrolled in the microbiome substudy collected biological specimens using study-provided kits.

The study protocol was reviewed and approved by Sterling Institutional Review Board (Sterling IRB; master reference 15424-*MASTER; study-site reference 15424-OSKPala). The protocol specified adherence to the ethical principles of the Declaration of Helsinki and applicable Good Clinical Practice guidelines. Electronic informed consent was obtained before study-specific procedures. Participant confidentiality was maintained through unique study identifiers, restricted data access, and secure electronic records.

### 2.2. Study Population and Eligibility Criteria

Eligible participants were women aged 35–55 years experiencing symptoms associated with perimenopause, including menstrual irregularities, vasomotor symptoms, or changes in mood and well-being. Participants were required to be in generally good health based on self-reported medical history, have acceptable screening vital signs, and agree to maintain their usual dietary, physical activity, and lifestyle patterns throughout the study.

Additional eligibility requirements included access to a smartphone or the internet for remote assessments, willingness to comply with study procedures, and avoidance of additional probiotic, prebiotic, postbiotic, hormonal, or menopause-support supplements during the intervention. Women of childbearing potential were required to use an acceptable method of contraception. Participants selected for the microbiome substudy additionally agreed to provide stool and vaginal specimens.

Exclusion criteria included pregnancy, breastfeeding, planned pregnancy, use of hormone replacement therapy or other hormonal medications within 30 days before enrollment, and gynecological disorders potentially affecting hormonal function, including endometriosis, polycystic ovary syndrome, and ovarian cysts. Women with unstable cardiovascular, hepatic, renal, or significant metabolic disorders; gastrointestinal conditions potentially affecting absorption or microbial composition; or known hypersensitivity to formulation ingredients were excluded. Additional exclusions included participation in another investigational clinical study within the preceding 30 days and medical, psychiatric, or practical circumstances considered likely to compromise participant safety, adherence, or data interpretation.

Eligibility was established through remote screening and review of protocol-defined inclusion and exclusion criteria before randomization.

### 2.3. Randomization, Blinding, and Study Intervention

Participants were allocated to the investigational formulation or placebo using a computer-generated randomization sequence with a 1:1 allocation ratio. The protocol assigned responsibility for generating and maintaining the allocation schedule to designated unblinded personnel who were not involved in participant management or outcome assessment. Products were labeled using participant randomization codes to maintain allocation concealment. Participants, investigators, study personnel, and analysts were blinded to treatment assignment.

The investigational formulation, resW Perimenopause Postbiotic (Resbiotic Nutrition, USA), combined heat-inactivated *Lactiplantibacillus plantarum* RSB11 with botanical extracts, L-theanine, and micronutrients. The daily serving of two capsules contained 40 mg of heat-inactivated *L. plantarum* RSB11, 40 mg of black cohosh (*Actaea racemosa*) extract, 40 mg of chasteberry (*Vitex agnus-castus*) extract, 200 mg of L-theanine, 400 mg of magnesium glycinate (approximately 50 mg elemental magnesium), 15 µg of vitamin D3, 2 mg of vitamin B6, and 100 µg of vitamin B12.

The placebo contained microcrystalline cellulose, magnesium stearate, and silica in hydroxypropyl methylcellulose capsules. Active and placebo products were matched in appearance, weight, taste, and packaging.

Participants were instructed to take two capsules once daily for 28 consecutive days, preferably before breakfast. Study products were distributed for home administration and stored under ambient conditions, protected from excessive moisture and direct light. The trial evaluated the finished formulation; the contributions of individual ingredients were not assessed separately.

### 2.4. Clinical Outcome Measures

Clinical outcomes were assessed electronically at baseline and week 4 using questionnaires based on the Greene Climacteric Scale and Cervantes Short-Form. An interim GCS assessment was administered at week 2. The analyses evaluated total operational scores and selected symptom or quality-of-life domains.

#### 2.4.1. Modified Greene Climacteric Scale

Climacteric symptoms were evaluated using a 23-item questionnaire adapted from the Greene Climacteric Scale (GCS) [10]. The study instrument incorporated additional questions addressing forgetfulness and mental fogginess to capture cognitive symptoms relevant to the perimenopausal transition.

Each item was scored on a four-point scale ranging from 0 (not at all) to 3 (extremely). The 23 item scores were summed to generate a study-specific total score ranging from 0 to 69. All item responses were included as recorded, without reverse-coding. Domain scores were calculated according to the questionnaire administered in the study, comprising anxiety (items 1–5), depression (items 6–13), physical symptoms (items 14–20), vasomotor symptoms (items 21–22), and sexual symptoms (item 23). Scores were prorated when at least 80% of the relevant items were completed. The administered questionnaire and scoring instructions are provided in the Supplementary Materials.

#### 2.4.2. Modified Cervantes Short-Form Questionnaire

Menopause-related quality of life was evaluated using a 17-item questionnaire adapted from the Cervantes Short-Form [11]. An additional question addressing emotional sensitivity and mood swings was incorporated to broaden the assessment of psychological symptoms during perimenopause.

Responses were scored from 0 (never) to 5 (always), and the 17 items were summed to generate a study-specific total score ranging from 0 to 85. The questionnaire assessed four domains: menopause and health (seven items), psychological well-being (five items), sexuality (three items), and couple relationships (two items). Scores were prorated when at least 80% of the relevant items were completed. The administered questionnaire and scoring procedures are provided in the Supplementary Materials.

### 2.5. Gut and Vaginal Microbiome Assessments

An exploratory microbiome substudy included 20 participants (10 per treatment group), who provided paired stool and vaginal specimens at baseline and week 4 using study-provided collection kits. Specimens were collected at home and returned for laboratory analysis. Microbial communities were characterized using shotgun metagenomic sequencing to assess taxonomic composition and relative abundance. Taxa were identified at the species level where supported by the sequencing data, and relative abundances were expressed as percentages of the detected microbial community. Gut microbiome profiling additionally included sequencing-derived functional-capacity estimates associated with selected microbial metabolic processes. Longitudinal observations were matched using participant identifiers.

#### 2.5.1. Gut Microbiome Analysis

Gut microbial composition was characterized using taxonomic relative-abundance profiles and measures of community diversity. Alpha diversity was evaluated using the Shannon diversity index and species richness. Community-level differences were examined using Bray–Curtis dissimilarity and principal coordinates analysis.

Additional exploratory analyses examined microbial functional-capacity metrics associated with butyrate production and β-glucuronidase. These metrics were derived from metagenomic profiling and expressed as reads per kilobase per million mapped reads (RPKM), a sequencing-normalized measure of the abundance of microbial genetic sequences associated with the reported functions.

The functional-capacity estimates were interpreted as indicators of microbial genetic potential rather than direct measurements of butyrate concentrations, β-glucuronidase enzymatic activity, or downstream physiological effects.

#### 2.5.2. Vaginal Microbiome Analysis

Vaginal microbial composition was assessed using species-level taxonomic profiles, with relative abundance expressed as the percentage of the detected microbial community. Analyses focused on total *Lactobacillus* relative abundance and selected species, including *L. crispatus*, *L. iners*, *L. gasseri*, and *L. jensenii*. Longitudinal changes in community structure were further characterized using Shannon diversity and species richness calculated from the microbiome analysis dataset. Between-group differences were evaluated using paired baseline and week-4 observations.

### 2.6. Treatment Adherence and Safety Monitoring

Adherence and safety were monitored throughout the intervention using electronic participant reporting and scheduled remote assessments.

Participants recorded product intake through daily electronic check-ins. Adherence was assessed as the proportion of scheduled doses taken during the intervention, with at least 85% adherence defined as acceptable in the protocol.

Adverse events were monitored from the first administration of study product through study completion, irrespective of their suspected relationship to the intervention. Events were documented according to onset, duration, severity, outcome, and investigator-assessed causality. Serious adverse events were defined according to standard clinical research criteria.

Study personnel reviewed adherence, adverse events, and concomitant medication use at interim and end-of-study assessments. Participants could withdraw at any time. The protocol specified discontinuation of study product in circumstances including pregnancy, clinically significant adverse events, persistent nonadherence, or investigator-determined safety concerns.

At week 4, an electronic consumer feedback survey assessed perceived symptom changes, well-being, and overall product experience.

### 2.7. Statistical Analysis

The study was designed as an exploratory randomized controlled trial with a target clinical analysis population of approximately 80 participants. A total of 86 participants were randomized, of whom 80 (40 per group) completed the clinical assessments and were included in the reported efficacy analyses. No formal sample-size calculation was performed, and the study was intended to provide preliminary estimates of treatment effects and variability for future confirmatory trials.

The reported efficacy analyses were based on participants with complete baseline and end-of-study assessments. Missing end-of-study outcomes were not imputed. Adherence was evaluated among these participants using the protocol-defined threshold of at least 85%. Safety outcomes were summarized descriptively for the same 80-participant analysis population. Continuous variables were summarized using means, standard deviations, medians, and ranges, as appropriate. Categorical variables were summarized as frequencies and percentages. Statistical tests were two-sided, with an exploratory significance threshold of 0.05.

#### 2.7.1. Primary Clinical Outcome Analysis

The primary analyses evaluated changes in GCS and Cervantes operational total scores from baseline to week 4. Between-group comparisons were performed using analysis of covariance (ANCOVA), with change from baseline as the dependent variable, treatment assignment as a fixed effect, and the corresponding baseline score as a covariate. Adjusted treatment differences were reported with 95% confidence intervals and two-sided p-values. Within-group changes were summarized using paired comparisons.

#### 2.7.2. Domain-Level Clinical Analyses

Additional analyses examined baseline-to-week-4 changes in GCS and Cervantes domains. Between-group comparisons used baseline-adjusted ANCOVA models consistent with the principal analyses. Adjusted treatment differences, 95% confidence intervals, and nominal p-values were calculated for each domain. False discovery rate (FDR) correction was applied to the domain-level comparisons to account for multiple testing. These analyses were treated as exploratory.

#### 2.7.3. Microbiome Analyses

Microbiome analyses included paired baseline and week-4 observations from the 20-participant substudy. Between-group differences in changes in microbial diversity, taxonomic relative abundance, and selected functional-capacity metrics were assessed using baseline-adjusted ANCOVA where appropriate. Results were summarized using adjusted treatment differences, confidence intervals, and p-values. No imputation was performed for microbiome measurements. Given the sample size and number of microbial features examined, findings were interpreted as exploratory.

#### 2.7.4. Exploratory Clinical–Microbiome Correlations

Exploratory associations between changes in microbiome characteristics and clinical outcomes were evaluated using Spearman rank correlation coefficients. Analyses examined changes in butyrate-associated functional capacity, β-glucuronidase capacity, and vaginal *L. crispatus* relative abundance in relation to changes in GCS and Cervantes total operational scores. Correlations were calculated using participant-matched longitudinal change scores from the microbiome substudy. Nominal p-values were evaluated alongside FDR-adjusted results. These analyses were considered hypothesis-generating and were not intended to establish causal or mediating relationships between microbiome changes and clinical outcomes.

#### 2.7.5. Missing Data and Multiplicity

The protocol specified observed-data analyses without outcome imputation. Questionnaire assessments with at least 80% of items completed were eligible for prorating according to the applicable scoring procedures, whereas assessments below this threshold were treated as missing. No interim efficacy analysis was planned. The principal clinical analyses used the protocol-defined exploratory significance threshold. Additional domain-level and clinical–microbiome analyses were interpreted with consideration of multiple testing and their exploratory nature.

## 3. Results

### 3.1. Study Population and Baseline Characteristics

Of 95 women assessed for eligibility, nine were excluded during screening and 86 were randomized equally between resW and placebo. Six participants subsequently withdrew because of protocol noncompliance, leaving 80 participants (40 per group) with baseline and end-of-study clinical assessments. The exploratory microbiome substudy included 20 participants (10 per group), all of whom contributed paired stool and vaginal specimens at baseline and week 4.

At baseline, the mean Greene Climacteric Scale (GCS) operational total score was 23.65 ± 9.06 in the resW group and 21.35 ± 9.59 in the placebo group. Corresponding Cervantes operational total scores were 43.5 ± 15.8 and 38.6 ± 17.3, respectively. Baseline characteristics are summarized in Table 1.

**Table 1.**
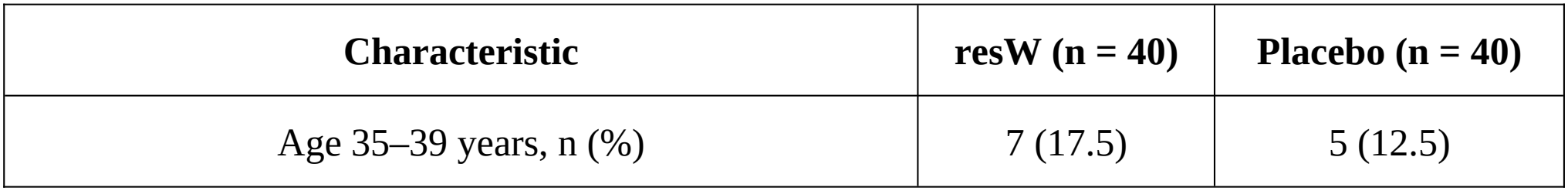
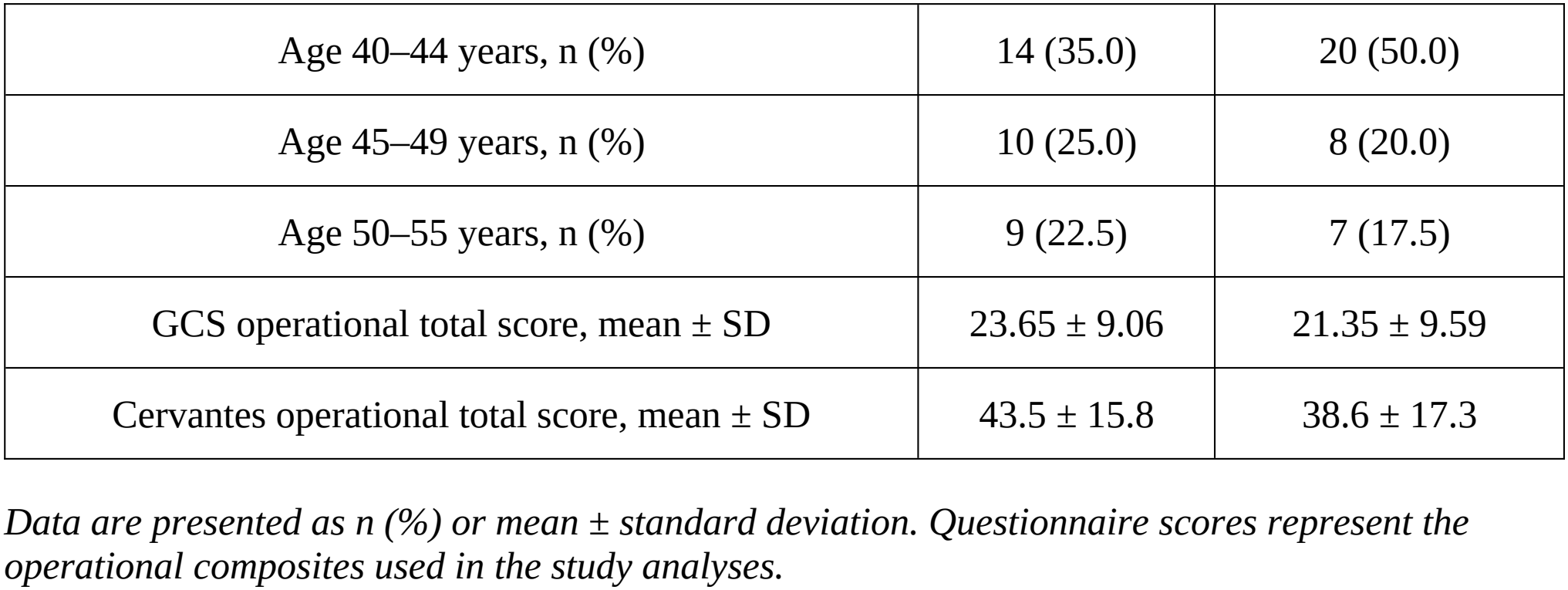
Baseline demographic and clinical characteristics of participants assigned to resW or placebo.

### 3.2. Changes in Menopause-Related Quality of Life

Over the four-week intervention, Cervantes operational total scores decreased in both groups, with a greater reduction in participants receiving resW. Mean scores declined from 43.5 ± 15.8 at baseline to 23.5 ± 13.7 at week 4 in the resW group, corresponding to a mean change of −20.1 points. In the placebo group, scores decreased from 38.6 ± 17.3 to 28.3 ± 17.4, with a mean change of −10.3 points. The baseline-adjusted difference in change between groups was −8.43 points (95% confidence interval [CI], −12.99 to −3.87; p = 0.000425), favoring resW (Figure 2A).

**Figure 1.**
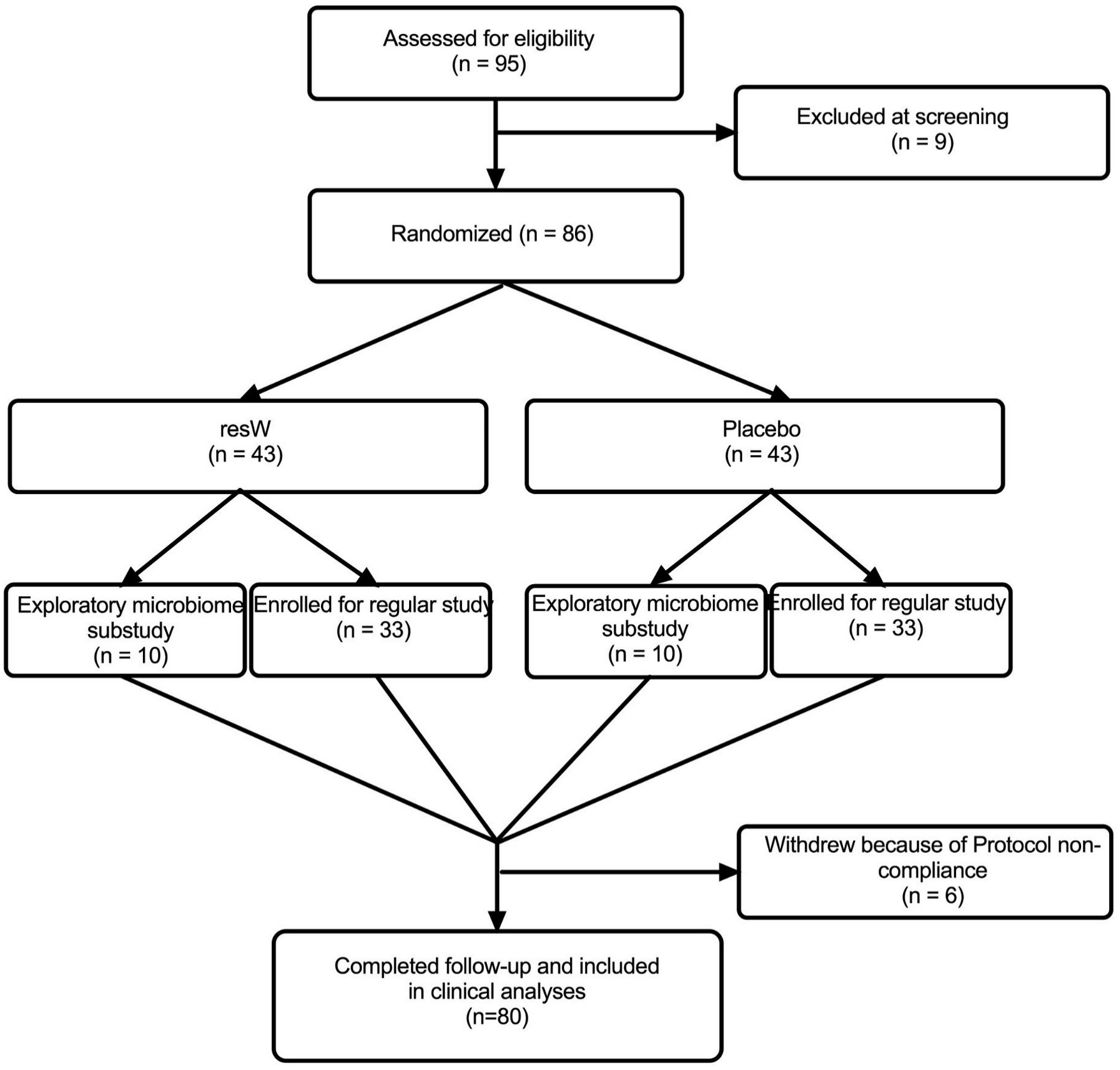
Participant disposition in the RESW101 randomized controlled trial. CONSORT flow diagram showing participant screening, randomization, follow-up, and inclusion in the clinical and exploratory microbiome analyses. Of the 95 women assessed for eligibility, 86 were randomized equally to resW or placebo, and 80 (40 per group) were included in the clinical analyses. Twenty participants (10 per group) contributed paired stool and vaginal specimens for the exploratory microbiome substudy.

**Figure 2.**
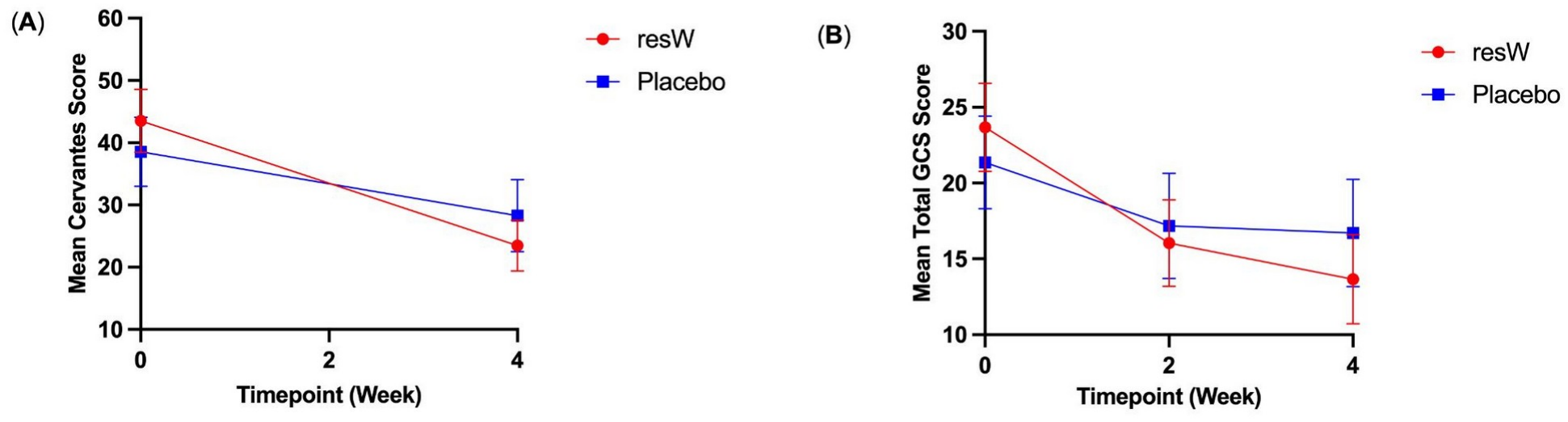
Changes in menopause-related quality of life and climacteric symptoms over four weeks. (A) Modified Cervantes operational total scores at baseline and week 4. (B) Modified Greene Climacteric Scale (GCS) operational total scores at baseline, week 2, and week 4. Group means are shown for the resW and placebo groups. Baseline-adjusted between-group differences in change at week 4 were −8.43 points for Cervantes (95% CI, −12.99 to −3.87; p = 0.000425) and −4.52 points for GCS (95% CI, −8.22 to −0.81; p = 0.0176). Between-group comparisons were performed using analysis of covariance (ANCOVA), adjusting for baseline scores.

Domain-level analyses identified differences in all four Cervantes domains. Relative to placebo, resW was associated with greater reductions in menopause and health scores (adjusted difference, −3.012; 95% CI, −5.214 to −0.809; p = 0.00801), psychological scores (−2.223; 95% CI, −3.838 to −0.608; p = 0.00760), sexuality scores (−1.978; 95% CI, −3.186 to −0.770; p = 0.00167), and couple relationship scores (−1.072; 95% CI, −1.788 to −0.356; p = 0.00386). All four comparisons remained significant following false discovery rate (FDR) adjustment (q < 0.01). The sexuality-domain analysis included 77 participants, whereas the other domains included 80 participants.

The domain-level findings were consistent with the overall reduction in Cervantes scores and indicated that the observed between-group difference was not restricted to a single quality-of-life domain (Figure 3A).

**Figure 3.**
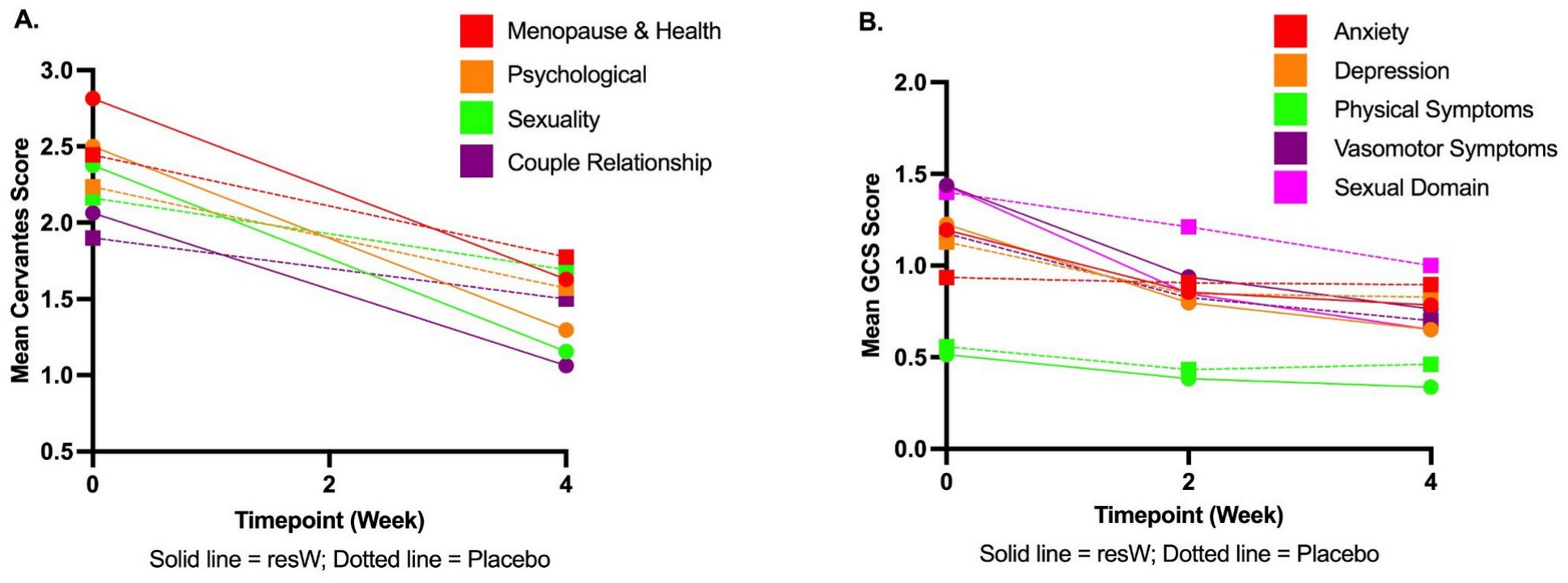
Domain-level changes in menopause-related symptoms during the four-week intervention. Changes in domain scores for (A) the modified Cervantes questionnaire and (B) the modified Greene Climacteric Scale (GCS), presented by treatment group across the available assessment time points. Scores reflect the study-specific item groupings and scoring procedures. Baseline-adjusted treatment comparisons, including corresponding confidence intervals and multiplicity-adjusted results, are reported in Sections 3.2 and 3.3. The panels display longitudinal domain scores; baseline-adjusted treatment-effect estimates are reported in the Results.

### 3.3. Changes in Climacteric Symptom Severity

GCS operational total scores also decreased during the intervention. In the resW group, mean scores declined from 23.65 ± 9.06 at baseline to 13.65 ± 9.20 at week 4, corresponding to a mean reduction of 10.00 points. In the placebo group, mean scores decreased from 21.35 ± 9.59 to 16.68 ± 11.09, representing a reduction of 4.68 points. The baseline-adjusted between-group difference in change was −4.52 points (95% CI, −8.22 to −0.81; p = 0.0176), favoring resW (Figure 2B).

At the week-2 assessment, mean GCS scores were 16.03 ± 8.95 in the resW group and 17.13 ± 10.84 in the placebo group. The difference in mean scores between treatment groups was more pronounced at week 4 than at the interim assessment.

The domain-level analyses showed a more selective pattern than the total-score results. Nominally significant between-group differences favored resW for anxiety (adjusted difference, −1.017; 95% CI, −1.978 to −0.056; p = 0.03832), depression (−1.841; 95% CI, −3.659 to −0.024; p = 0.04715), and sexual symptoms (−0.391; 95% CI, −0.671 to −0.111; p = 0.00687). Following FDR correction, only the sexual domain remained statistically significant (q = 0.0343). The adjusted q-values for anxiety and depression were 0.0786.

No significant between-group differences were observed for physical symptoms (adjusted difference, −0.716; 95% CI, −1.728 to 0.296; p = 0.16270) or vasomotor symptoms (−0.154; 95% CI, −0.705 to 0.397; p = 0.57966). Thus, although the overall GCS score showed a statistically significant treatment difference, the individual domains did not demonstrate uniformly significant responses after adjustment for multiple comparisons (Figure 3B).

### 3.4. Gut Microbiome Responses

#### 3.4.1. Gut Microbial Diversity

Analysis of paired stool samples identified differences in gut microbial alpha diversity between treatment groups. Mean Shannon diversity increased from 5.714 at baseline to 6.423 at week 4 in the resW group, corresponding to a mean change of +0.709. In contrast, the placebo group showed a decrease from 5.991 to 5.435, corresponding to a mean change of −0.557. The baseline-adjusted between-group difference was +1.200 (95% CI, 0.524 to 1.877; p = 0.00162; Figure 4A).

**Figure 4.**
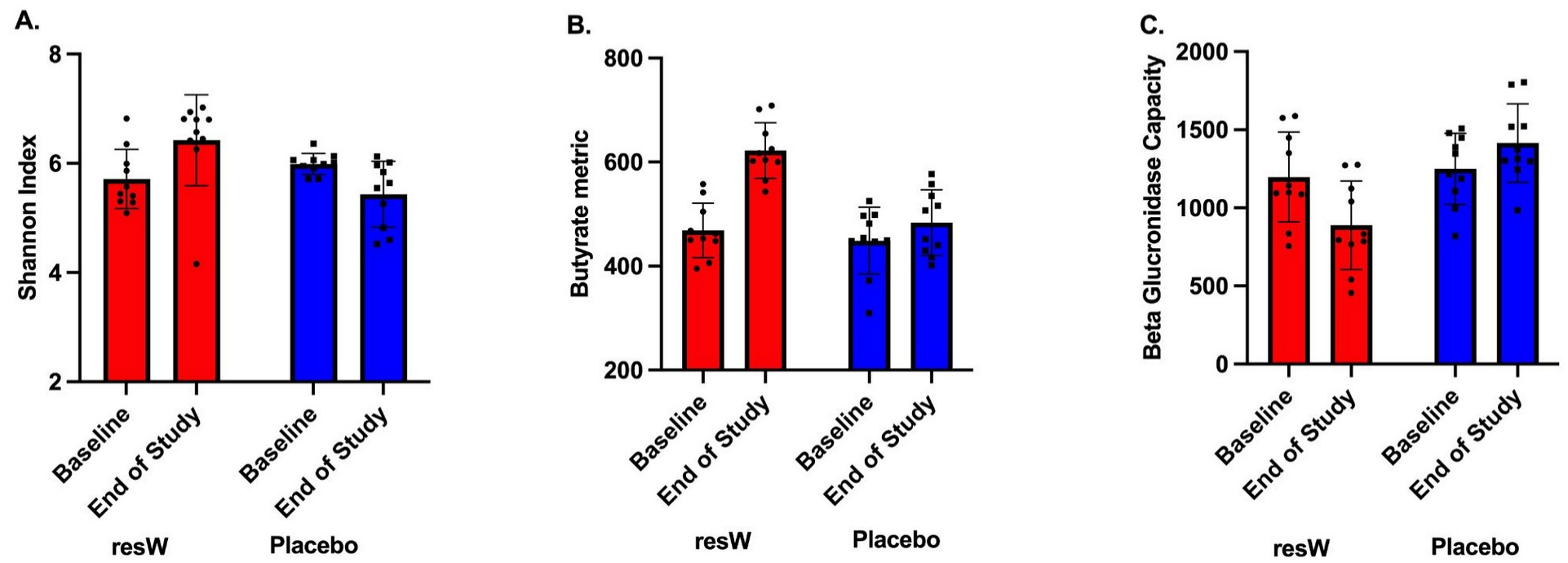
Gut microbial diversity and functional-capacity responses following four weeks of supplementation. Changes from baseline to week 4 in (A) Shannon diversity, (B) butyrate-associated functional capacity, and (C) β-glucuronidase functional capacity. Analyses included paired stool specimens from 20 participants (resW, n = 10; placebo, n = 10). Bars represent group-level mean values with individual participant observations overlaid. Between-group differences were assessed using ANCOVA, adjusting for baseline values. Functional-capacity metrics are expressed as reads per kilobase per million mapped reads (RPKM) and represent sequencing-derived estimates of microbial genetic potential rather than direct measurements of metabolite concentrations or enzymatic activity.

Species richness did not show a comparable between-group difference. Mean richness decreased from 995.4 to 951.2 in the resW group and from 957.4 to 926.9 in the placebo group. The adjusted between-group difference was −1.867 (95% CI, −126.11 to 122.37; p = 0.9750). The observed difference in gut alpha diversity was therefore reflected in the Shannon index rather than in the number of detected species.

#### 3.4.2. Gut Microbial Functional-Capacity Metrics

The exploratory functional analyses identified between-group differences in the reported butyrate-associated and β-glucuronidase functional-capacity metrics.

Butyrate-associated functional capacity increased from 468.7 RPKM at baseline to 622.1 RPKM at week 4 in the resW group, corresponding to a mean increase of 153.4 RPKM. In the placebo group, the corresponding values increased from 448.4 to 483.4 RPKM, representing a mean change of 35.0 RPKM. The baseline-adjusted between-group difference was +126.8 RPKM (95% CI, 80.26 to 173.41; p = 0.0000238; Figure 4B).

In contrast, β-glucuronidase functional capacity decreased from 1198.1 to 889.1 RPKM in the resW group, corresponding to a mean reduction of 309.0 RPKM. The placebo group showed an increase from 1250.2 to 1415.3 RPKM, representing a mean change of 165.1 RPKM. The baseline-adjusted between-group difference was −492.6 RPKM (95% CI, −696.75 to −288.44; p = 0.0000907; Figure 4C).

These findings indicate differences in the sequencing-derived abundance of microbial genetic features associated with the reported functions. The measurements do not establish corresponding changes in metabolite concentrations or enzymatic activity.

### 3.5. Vaginal Microbiome Responses

#### 3.5.1. Vaginal Microbial Diversity

Vaginal microbial diversity showed a different pattern from the gut microbiome. Mean vaginal Shannon diversity decreased from 1.086 at baseline to 0.608 at week 4 in the resW group, corresponding to a mean reduction of 0.479. In contrast, Shannon diversity increased from 0.996 to 1.199 in the placebo group, representing a mean increase of 0.202. The adjusted between-group difference was −0.611 (95% CI, −1.001 to −0.221; p = 0.00418; Figure 5A).

**Figure 5.**
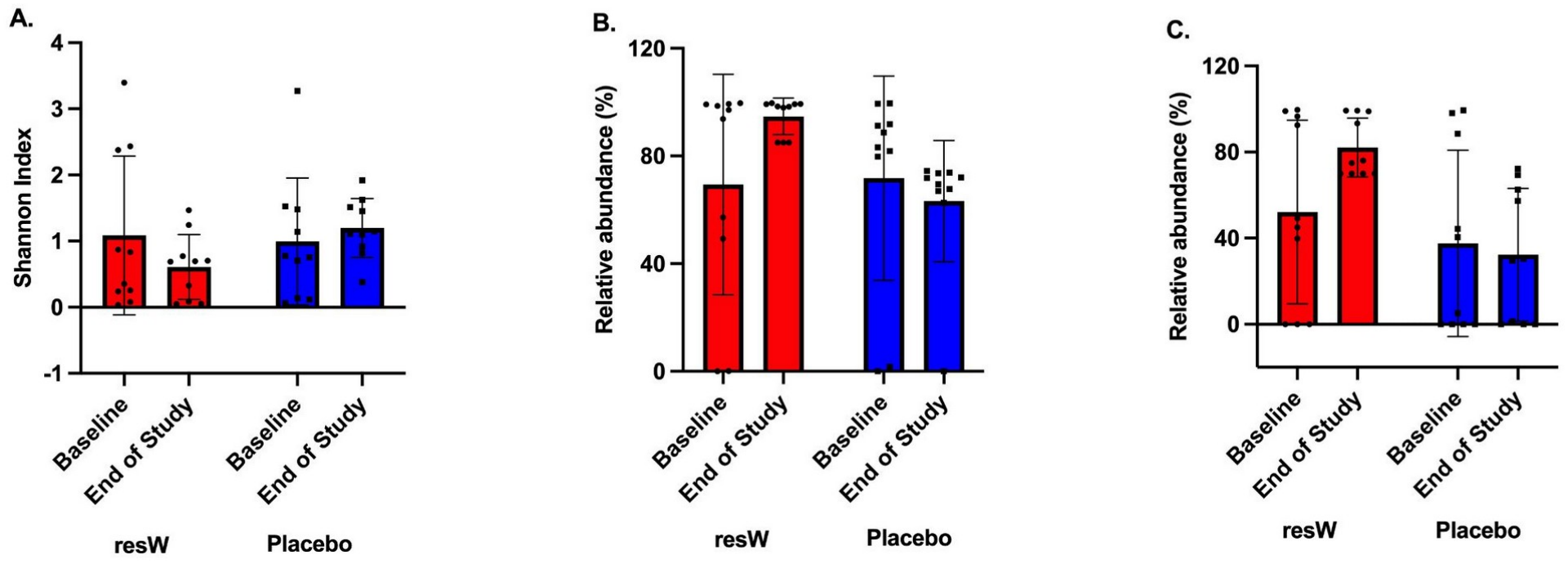
Vaginal microbial diversity and Lactobacillus composition following four weeks of supplementation. Changes from baseline to week 4 in (A) vaginal Shannon diversity, (B) total *Lactobacillus* relative abundance, and (C) *Lactobacillus crispatus* relative abundance. Analyses included 20 participants with paired vaginal specimens (resW, n = 10; placebo, n = 10). Bars represent group-level mean values with individual participant observations overlaid. Relative abundances are expressed as percentages of the sequenced microbial community. Between-group comparisons were performed using baseline-adjusted ANCOVA.

Vaginal species richness did not differ significantly between groups. Mean richness changed from 120.9 to 121.7 in the resW group and from 144.8 to 124.3 in the placebo group. The baseline-adjusted difference was +10.36 (95% CI, −61.01 to 81.73; p = 0.7632).

#### 3.5.2. Vaginal *Lactobacillus* Composition

The reduction in vaginal Shannon diversity in the resW group was accompanied by a marked increase in the relative abundance of *Lactobacillus* species.

Mean total *Lactobacillus* relative abundance increased from 69.43% at baseline to 94.73% at week 4 in the resW group, representing an increase of 25.30 percentage points. In the placebo group, total *Lactobacillus* relative abundance decreased from 71.72% to 63.25%, corresponding to a reduction of 8.47 percentage points. The between-group difference was statistically significant (p < 0.001; Figure 5B).

The most pronounced species-level change was observed for *Lactobacillus crispatus*. Mean relative abundance increased from 52.17% to 82.20% in the resW group, representing a gain of 30.03 percentage points. In contrast, *L. crispatus* relative abundance decreased from 37.60% to 32.28% in the placebo group, a reduction of 5.32 percentage points (p < 0.001; Figure 5C).

Other vaginal *Lactobacillus* species did not show statistically significant between-group differences. The p-values for *L. iners*, *L. gasseri*, and *L. jensenii* were 0.221, 0.207, and 0.161, respectively.

Taken together, the vaginal microbiome analyses showed a reduction in Shannon diversity alongside increased relative dominance of *Lactobacillus*, particularly *L. crispatus*, in participants receiving resW.

### 3.6. Exploratory Associations Between Microbiome Changes and Clinical Outcomes

Exploratory Spearman correlation analyses were conducted to examine whether changes in selected microbial measures were associated with changes in clinical outcomes among the 20 participants in the microbiome substudy.

An inverse association was observed between changes in vaginal *L. crispatus* relative abundance and changes in Cervantes operational total scores (ρ = −0.472; p = 0.03576). A similar association was observed for changes in *L. crispatus* relative abundance and GCS operational total scores, although this did not reach nominal statistical significance (ρ = −0.418; p = 0.06689).

Changes in the butyrate-associated functional-capacity metric were weakly associated with changes in GCS scores (ρ = −0.225; p = 0.34079) and Cervantes scores (ρ = −0.281; p = 0.22994). Similarly, changes in β-glucuronidase capacity were associated with changes in GCS (ρ = 0.269; p = 0.25102) and Cervantes scores (ρ = 0.294; p = 0.20849), although neither association was statistically significant.

Following FDR correction across the six exploratory comparisons, none of the associations remained statistically significant. The nominal association between *L. crispatus* and Cervantes score change had an adjusted q-value of 0.2007. These analyses therefore did not identify a statistically robust association between the measured microbiome changes and clinical responses after accounting for multiple testing (Table 2).

**Table 2.**
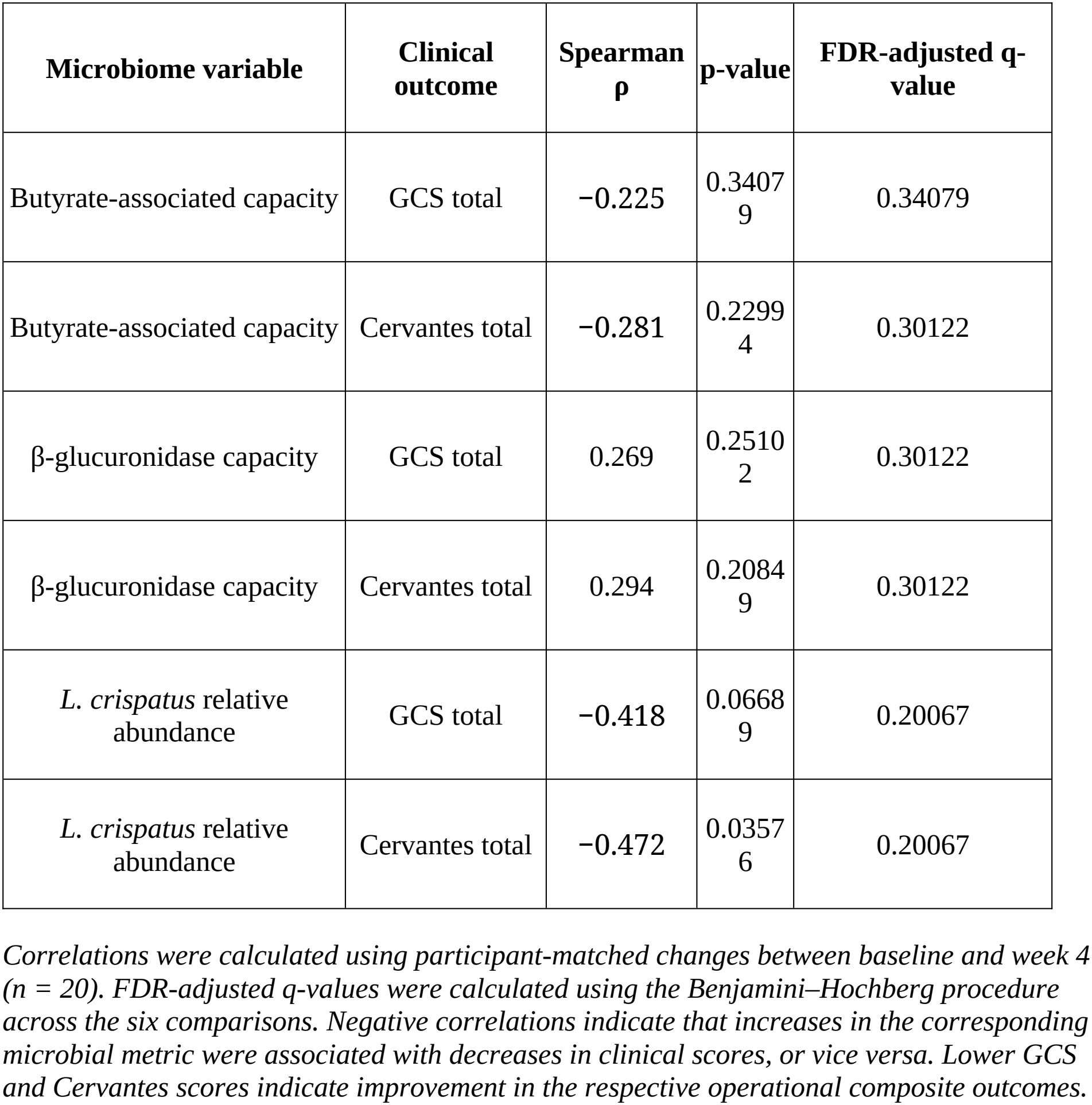
Exploratory associations between longitudinal microbiome changes and changes in clinical outcomes.

### 3.7. Treatment Adherence and Safety

Treatment adherence was high in both groups. All 40 participants receiving resW (100%) and 39 of 40 participants receiving placebo (97.5%) met the protocol-defined adherence threshold of at least 85%.

Adverse events were reported by four participants in the resW group (10.0%) and five participants in the placebo group (12.5%), corresponding to four and 14 reported events, respectively. The proportion of participants reporting adverse events was comparable between groups. Safety outcomes were evaluated descriptively, and the study was not powered to detect differences in adverse-event rates.

## 4. Discussion

In this four-week randomized, double-blind, placebo-controlled trial, supplementation with a multi-ingredient formulation containing heat-inactivated *Lactiplantibacillus plantarum* RSB11 was associated with greater improvements in patient-reported perimenopausal symptoms and menopause-related quality of life than placebo. These clinical differences were accompanied by changes in intestinal and vaginal microbial communities among participants enrolled in the exploratory substudy. Gut microbial Shannon diversity increased in the intervention group, alongside changes in functional-capacity metrics associated with butyrate metabolism and β-glucuronidase. In the vaginal microbiome, the intervention was associated with reduced Shannon diversity and increased relative abundance of *Lactobacillus*, particularly *L. crispatus*. Although these observations suggest that the formulation may influence several physiological domains during the menopausal transition, the study was not designed to determine whether the microbiome changes contributed to the clinical responses.

### 4.1. Clinical Outcomes and Perimenopausal Symptom Burden

The principal clinical finding was a greater reduction in both Cervantes and Greene Climacteric Scale (GCS) operational total scores among participants receiving the investigational formulation. The baseline-adjusted between-group differences were −8.43 points for the Cervantes composite and −4.52 points for the GCS composite, both favoring the intervention.

Improvements in the Cervantes scores extended across menopause and health, psychological well-being, sexuality, and couple relationships. All four domain-level comparisons remained significant after correction for multiple testing, indicating that the overall treatment difference was not confined to a single dimension of quality of life. The GCS analyses showed a more selective pattern. Although anxiety, depression, and sexual symptom scores demonstrated nominally significant between-group differences, only the sexual domain remained significant after false-discovery-rate adjustment. Physical and vasomotor symptom domains did not differ significantly between treatment groups.

This distinction is relevant to the interpretation of the clinical findings. Perimenopausal symptom burden encompasses physiological and psychosocial dimensions that may not respond uniformly to an intervention. Sleep disruption, mood changes, sexual concerns, and vasomotor symptoms frequently coexist, but their underlying contributors and patterns of change are not necessarily identical [1,2]. The present findings support further investigation of the formulation’s effects on overall symptom burden and quality of life while providing less consistent evidence for effects on individual symptom categories. In particular, the absence of a significant between-group difference in the vasomotor domain does not support a specific conclusion regarding hot-flash relief.

The clinical outcomes must also be considered in relation to the composition of the investigational product. The formulation combined a heat-inactivated bacterial preparation with black cohosh, chasteberry, L-theanine, magnesium, and selected vitamins. Because these constituents were administered together, the observed differences cannot be attributed to RSB11 or any other ingredient independently. Nor can the study establish whether interactions among ingredients contributed to the clinical response. The findings therefore apply to the finished formulation evaluated in this trial.

### 4.2. Gut Microbiome Diversity and Functional Responses

The exploratory gut microbiome analyses identified a greater increase in Shannon diversity among participants receiving resW than among those receiving placebo. In contrast, species richness did not differ significantly between groups. As Shannon diversity reflects both the number of detected taxa and their relative distribution, the divergence between these measures suggests that the observed response was not simply attributable to an increase in the number of microbial species. Changes in the relative abundance and evenness of community members may also have contributed.

Differences in intestinal microbial composition and functional potential have previously been associated with menopausal status, including in the observational study by Peters et al. [3]. These findings provide context for the present observations but do not establish an optimal microbial diversity profile during perimenopause. Greater Shannon diversity may reflect a more even community structure, although it does not necessarily indicate improved intestinal function or confer a clinical benefit. The significance of diversity changes depends on the broader ecological and physiological setting.

The functional analyses identified two additional responses: increased butyrate-associated functional capacity and reduced β-glucuronidase-associated capacity relative to placebo. Both measures were derived from metagenomic profiling and expressed as RPKM, reflecting the normalized abundance of microbial genetic features associated with the respective functions. Although these pathways are relevant to host physiology, the findings must be distinguished from direct evidence of altered biochemical activity. In particular, the observed changes do not establish increased butyrate production or reduced estrogen deconjugation.

Butyrate is a microbial fermentation product involved in intestinal epithelial metabolism, barrier function, immune regulation, and cellular signaling [5]. Its physiological relevance extends beyond the gastrointestinal tract through mechanisms that may influence systemic inflammatory and metabolic processes. Interactions between microbial metabolites and neural, endocrine, and immune signaling pathways have also contributed to interest in the microbiota–gut–brain axis [6]. Together, these observations provide a rationale for investigating butyrate-associated microbial functions alongside perimenopausal symptoms. Nevertheless, the sequencing-derived increase observed in this study does not establish a corresponding increase in intestinal or circulating butyrate concentrations.

The reduction in the β-glucuronidase-associated metric warrants similarly careful interpretation. Intestinal microbial β-glucuronidases participate in the deconjugation of endogenous and exogenous compounds, including estrogen glucuronides, and may thereby influence enterohepatic metabolism [4]. Experimental studies have shown that selected human gut microbial β-glucuronidases can reactivate conjugated estrogens, although substrate recognition and catalytic activity differ among enzyme classes [12]. Consequently, total microbial β-glucuronidase-associated capacity cannot be assumed to reflect estrogen-specific deconjugation.

Neither circulating estrogen concentrations nor direct β-glucuronidase activity were measured in this study. The reduction in the reported functional metric therefore does not establish altered estrogen recirculation, improved hormonal balance, or an endocrine mechanism underlying the observed clinical differences. Addressing these questions would require more detailed characterization of microbial enzymes, direct functional measurements, and concurrent assessment of relevant hormone metabolites.

Taken together, the gut microbiome findings suggest that the intervention was accompanied by changes in microbial community structure and selected functional characteristics. Their physiological consequences remain to be determined.

### 4.3. Vaginal Microbiome Composition and *Lactobacillus* Dominance

The vaginal microbiome demonstrated a response distinct from that observed in the gut. Shannon diversity decreased in the intervention group, while total *Lactobacillus* relative abundance increased from approximately 69% to 95%. This shift was accompanied by an increase in *L. crispatus* relative abundance from approximately 52% to 82%. Neither total *Lactobacillus* nor *L. crispatus* showed a comparable increase in the placebo group.

The direction of the vaginal diversity response is biologically relevant because microbial diversity has different implications across intestinal and vaginal ecosystems. Unlike the gut, where microbial communities support a broad range of metabolic functions, the vaginal microbiome is frequently characterized by dominance of one or a small number of *Lactobacillus* species [7,8]. A reduction in vaginal Shannon diversity may therefore reflect increased dominance by a particular *Lactobacillus* species rather than an unfavorable loss of microbial diversity.

Among the predominant vaginal lactobacilli, *L. crispatus* is of particular interest because its dominance is commonly associated with a lactate-rich vaginal environment. However, microbial composition represents only one component of vaginal physiology. Epithelial maturation, glycogen availability, local immune responses, and hormonal conditions may also influence the vaginal microbial environment [8].

Evidence from reproductive-aging cohorts illustrates this complexity. In the Study of Women’s Health Across the Nation, Waetjen et al. examined relationships among estrogen concentrations, vaginal microbial communities, and genitourinary symptoms in postmenopausal women. Associations between microbial community characteristics and symptoms were not uniform [13]. Reviews of the postmenopausal vaginal microbiome have similarly emphasized that changes in microbial composition do not necessarily correspond to predictable changes in genitourinary health [14].

The present findings should therefore be interpreted as a shift in vaginal microbial composition toward greater relative *L. crispatus* dominance rather than direct evidence of improved vaginal health. Although vaginal pH was included among the exploratory outcomes in the study protocol, corresponding physiological measurements were not available in the analyzed results. The study also did not establish whether the observed microbial changes were accompanied by alterations in vaginal lactate concentrations, epithelial maturation, or local inflammatory responses.

An additional consideration is that the investigational formulation was administered orally and contained heat-inactivated microorganisms. The observed increase in vaginal *Lactobacillus* relative abundance cannot be interpreted as direct colonization by the administered bacterial strain. Similarly, the study does not establish that the formulation acted through a specific gut–vaginal communication pathway. The underlying processes may involve several host and microbial factors that were not directly examined.

### 4.4. Relationships Between Microbiome Changes and Clinical Outcomes

The exploratory correlation analyses examined whether changes in selected microbial characteristics were associated with changes in clinical outcomes. Among the six correlations evaluated, the strongest nominal association was between increasing vaginal *L. crispatus* relative abundance and decreasing Cervantes operational total scores. However, this association did not remain statistically significant after correction for multiple comparisons. No significant adjusted correlations were identified between the selected gut functional-capacity metrics and either clinical outcome.

These findings do not establish that the measured microbiome changes mediated the clinical responses. Equally, the absence of statistically significant adjusted correlations does not exclude biological relationships that the study may have been insufficiently powered to detect. The microbiome substudy included only 20 participants, and the analyses were limited to selected microbial measures collected at two time points.

Relationships between microbial composition and perimenopausal symptom burden are likely to involve several interacting physiological processes. Menopausal symptoms are influenced by ovarian endocrine dynamics, neuroendocrine regulation, metabolic status, sleep, psychological factors, and other determinants. Microbial changes may occur alongside these processes without necessarily initiating or directly mediating them.

Future studies incorporating repeated microbiome sampling, microbial metabolites, hormone measurements, and relevant physiological biomarkers would permit a more detailed examination of temporal relationships. Such approaches may help distinguish microbial changes that precede clinical improvement from those occurring concurrently or as downstream responses.

### 4.5. Study Strengths and Limitations

Several aspects of the study strengthen its contribution to the emerging literature on perimenopausal health and the microbiome. The randomized, double-blind, placebo-controlled design provided a framework for evaluating changes in patient-reported outcomes against a concurrent comparator. The inclusion of both climacteric symptom and menopause-related quality-of-life assessments allowed clinical responses to be examined across complementary dimensions of the menopausal experience. Furthermore, the longitudinal characterization of intestinal and vaginal microbial communities within the same intervention study offered an opportunity to examine responses across two distinct microbial ecosystems. The integration of clinical and microbiome outcomes is particularly relevant given the growing interest in host–microbial interactions during reproductive aging.

These findings should nevertheless be considered in light of several limitations. The study was exploratory, with a modest sample size and a four-week intervention period. Although between-group differences were observed in the principal clinical outcomes, the trial was not formally powered to evaluate individual symptom domains or establish the durability of treatment responses. The microbiome substudy, which included 10 participants per treatment group, was similarly intended to provide preliminary evidence of microbial changes rather than definitive estimates of treatment effects. The number of exploratory comparisons also warrants caution, particularly when interpreting findings from individual microbial features or clinical domains.

The study incorporated additional questionnaire items addressing cognitive and emotional symptoms relevant to perimenopause, including forgetfulness, mental fogginess, and mood sensitivity. These additions enabled a broader assessment of participant-reported experiences alongside established climacteric symptom and menopause-related quality-of-life domains. The resulting study-specific composite scores were consistently applied across treatment groups and should be interpreted according to the administered instruments and their scoring procedures. Future studies may further evaluate these expanded symptom measures alongside conventionally scored instruments to support comparisons across populations and interventions.

The microbiome analyses were based on sequencing-derived community profiles and functional-capacity estimates. Although these measurements provided insight into changes in microbial diversity, composition, and selected functional characteristics, they did not directly quantify microbial metabolite concentrations, enzymatic activity, or corresponding physiological responses. In particular, the observed changes in butyrate-associated and β-glucuronidase functional metrics cannot establish altered metabolite production or estrogen metabolism. Similarly, the increase in vaginal *L. crispatus* relative abundance was not accompanied by sufficient physiological measurements to determine its clinical implications. The exploratory correlations between microbial changes and symptom outcomes did not remain significant after correction for multiple comparisons, limiting conclusions regarding potential relationships between these responses.

Finally, the intervention comprised several botanical, microbial, and micronutrient constituents administered as a single formulation. The study was therefore designed to evaluate the finished product rather than determine the independent contributions of its components. Clinical assessments were also collected remotely through participant-reported questionnaires, and the study population consisted of generally healthy women within a defined age range. These considerations may influence the generalizability of the findings to women with different clinical characteristics or treatment histories.

Despite these limitations, the study provides preliminary randomized evidence of differences in perimenopausal symptom outcomes following supplementation with the multi-ingredient formulation, accompanied by distinct intestinal and vaginal microbiome responses. The findings provide a basis for larger, adequately powered trials incorporating longer follow-up, standardized clinical scoring, and complementary functional and physiological measurements to establish the reproducibility and clinical relevance of these observations.

### 4.6. Implications and Future Research

The concurrent evaluation of symptom outcomes and two microbial ecosystems provides a framework for future studies of nutritional interventions during the menopausal transition. The present findings suggest that a multi-ingredient postbiotic-containing formulation may influence patient-reported symptoms and be accompanied by measurable microbial changes over a relatively short intervention period.

Future trials could evaluate the additional cognitive and emotional symptom questions alongside conventionally scored GCS and Cervantes outcomes, allowing both broader symptom characterization and comparison with established clinical instruments. Longer intervention and follow-up periods would help determine whether the observed clinical differences persist and whether changes in microbial communities remain stable.

Future mechanistic investigations would benefit from integrating shotgun metagenomics with metabolomic analyses, quantitative microbial measurements, and endocrine biomarkers. In the intestinal microbiome, direct determination of short-chain fatty acids and characterization of estrogen-active β-glucuronidase enzymes would help clarify the physiological significance of the observed functional-capacity changes. In the vaginal microbiome, measurements of pH, lactate, epithelial characteristics, and relevant genitourinary symptoms would provide a stronger basis for evaluating the consequences of increased *L. crispatus* dominance.

Studies designed to distinguish the contributions of the postbiotic, botanical, and micronutrient constituents would also help determine whether the clinical response is attributable to particular ingredients or to the finished formulation.

Overall, the findings support further evaluation of the formulation as a potential nutritional approach to perimenopausal symptom management, while underscoring the need for confirmatory clinical evidence and direct mechanistic investigation.

## 5. Conclusions

In this four-week randomized, double-blind, placebo-controlled trial, supplementation with a multi-ingredient formulation containing heat-inactivated *Lactiplantibacillus plantarum* RSB11 was associated with greater reductions in perimenopausal symptom burden and improvements in menopause-related quality-of-life scores compared with placebo. These clinical findings were accompanied by distinct changes in the intestinal and vaginal microbiomes. The exploratory substudy identified increased gut microbial Shannon diversity, changes in functional-capacity metrics associated with butyrate metabolism and β-glucuronidase, and greater vaginal *Lactobacillus* dominance, particularly *L. crispatus*. However, the observed microbial changes were not established as mediators of the clinical responses.

Together, these findings provide preliminary evidence supporting further investigation of the finished formulation for perimenopausal symptom management. Larger, adequately powered trials using standardized clinical outcome measures, longer follow-up, and complementary functional and physiological assessments are warranted to confirm these observations and clarify their biological and clinical significance.

## Supporting information

Supplementary Materials: Questionnaires, Scoring, and Study Procedures

## Supplementary Materials

The supplementary information includes the study questionnaires, scoring procedures, participant instructions, and sample collection protocols used in RESW101.

## Author Contributions

Conceptualization, T.M., O.S.K.P., T.N. and C.V.L.; methodology, T.M., O.S.K.P. and T.N.; investigation, T.M., O.S.K.P., T.N. and Y.Y.; data curation, O.S.K.P. and T.M.; formal analysis, O.S.K.P.; validation, T.M. and O.S.K.P.; visualization, O.S.K.P.; writing—original draft preparation, T.M.; writing—review and editing, T.M., O.S.K.P., T.N., K.S., A.A., Y.Y., A.G., N.A. and C.V.L.; supervision, T.N. and C.V.L.; project administration, T.M.

## Institutional Review Board Statement

The study was conducted in accordance with the Declaration of Helsinki and approved by Sterling Institutional Review Board (Protocol RESW101; master IRB reference 15424-*MASTER; study-site reference 15424-OSKPala).

## Informed Consent Statement

Electronic informed consent was obtained from all participants before enrollment and initiation of study-related procedures.

## Data Availability Statement

De-identified participant-level data supporting the findings of this study may be made available by the corresponding author upon reasonable request, subject to applicable ethical and privacy requirements, institutional approval, and appropriate data-sharing agreements. The study protocol and statistical analysis materials may also be requested from the corresponding author.

## Acknowledgments

The authors thank the study participants and the clinical research and laboratory teams who supported participant assessments, specimen collection, study coordination, and data management.

