## Supplementary Materials: Questionnaires, Scoring, and Study Procedures for "Clinical and Gut–Vaginal Microbiome Responses to a Multi-Ingredient Postbiotic-Containing Supplement in Perimenopausal Women: A Randomized, Double-Blind, Placebo-Controlled Trial"

### Modified Greene Climacteric Scale

Instructions: Please read each statement carefully and decide how much that symptom or feeling has bothered you. For each item, enter the number that best describes the severity of your experience. Please try to answer all questions.

Response options for all items: 0 = Not at all; 1 = A little; 2 = Quite a bit; 3 = Extremely.

Domain headings and item groupings below follow the study questionnaire version.

#### Psychological – Anxiety Subscale

***1. Heart beating quickly or strongly***

0 = Not at all
1 = A little
2 = Quite a bit
3 = Extremely

***2. Feeling tense or nervous***

0 = Not at all
1 = A little
2 = Quite a bit
3 = Extremely

***3. Difficulty sleeping***

0 = Not at all
1 = A little
2 = Quite a bit
3 = Extremely

***4. Enthusiastic***

0 = Not at all
1 = A little
2 = Quite a bit
3 = Extremely

***5. Attacks of anxiety or panic***

0 = Not at all
1 = A little
2 = Quite a bit
3 = Extremely

#### Psychological – Depression Subscale

***6. Difficulty concentrating/lack of focus***

0 = Not at all
1 = A little
2 = Quite a bit
3 = Extremely

***7. Feeling tired or lacking in energy***

0 = Not at all
1 = A little
2 = Quite a bit
3 = Extremely

***8. Loss of interest in most things***

0 = Not at all
1 = A little
2 = Quite a bit
3 = Extremely

***9. Feeling unhappy or depressed***

0 = Not at all
1 = A little
2 = Quite a bit
3 = Extremely

***10. Crying spells***

0 = Not at all
1 = A little
2 = Quite a bit
3 = Extremely

***11. Irritability***

0 = Not at all
1 = A little
2 = Quite a bit
3 = Extremely

***12. Forgetting things more than usual***

0 = Not at all
1 = A little
2 = Quite a bit
3 = Extremely

***13. Feeling mentally foggy or slower than before***

0 = Not at all
1 = A little
2 = Quite a bit
3 = Extremely

#### Physical Symptoms

***14. Feeling dizzy or faint***

0 = Not at all
1 = A little
2 = Quite a bit
3 = Extremely

***15. Pressure or tightness in the head***

0 = Not at all
1 = A little
2 = Quite a bit
3 = Extremely

***16. Parts of the body feeling numb***

0 = Not at all
1 = A little
2 = Quite a bit
3 = Extremely

***17. Headaches***

0 = Not at all
1 = A little
2 = Quite a bit
3 = Extremely

***18. Muscle and joint pains***

0 = Not at all
1 = A little
2 = Quite a bit
3 = Extremely

***19. Loss of sensation in hands or feet***

0 = Not at all
1 = A little
2 = Quite a bit
3 = Extremely

***20. Breathing difficulties***

0 = Not at all
1 = A little
2 = Quite a bit
3 = Extremely

#### Vasomotor Symptoms

***21. Hot flushes***

0 = Not at all
1 = A little
2 = Quite a bit
3 = Extremely

***22. Sweating at night***

0 = Not at all
1 = A little
2 = Quite a bit
3 = Extremely

#### Sexual Domain

***23. Loss of interest in sex***

0 = Not at all
1 = A little
2 = Quite a bit
3 = Extremely

**Scoring instructions:** Each item was scored from 0 to 3: 0 = Not at all; 1 = A little; 2 = Quite a bit; and 3 = Extremely. The 23 item scores were summed to calculate the modified operational total score, which ranged from 0 to 69. Higher scores indicated greater symptom severity. No items were weighted or reverse-scored.

Domain scores were calculated using the study questionnaire’s item groupings: Psychological - Anxiety (items 1-5; sum range 0-15), Psychological - Depression (items 6-13; sum range 0-24), Physical Symptoms (items 14-20; sum range 0-21), Vasomotor Symptoms (items 21-22; sum range 0-6), and Sexual Domain (item 23; range 0-3).

When at least 80% of the items were completed, the score was prorated using the mean of the completed items multiplied by the number of items in the scale or domain. Assessments with fewer than 80% of the relevant items completed were treated as missing. For the 23-item total, at least 19 items were required. The results were described as scores from the modified 23-item operational GCS.

### Modified Cervantes Short Form Scale

Instructions: Please read each statement carefully and decide how often that symptom or feeling has occurred or bothered you over the last two weeks. For each item, select the option that best describes the frequency of your experience. Please try to answer all questions.

Response options for all items: 0 = Never; 1 = Hardly ever; 2 = A few times; 3 = Many times; 4 = Almost always; 5 = Always.

#### Menopause & Health

***1. I feel tired more easily than before***

Never
Hardly ever
A few times
Many times
Almost always
Always

***2. I have difficulty sleeping***

Never
Hardly ever
A few times
Many times
Almost always
Always

***3. I feel physically older than my age***

Never
Hardly ever
A few times
Many times
Almost always
Always

***4. I experience hot flushes or night sweats***

Never
Hardly ever
A few times
Many times
Almost always
Always

***5. I worry more about illness or aging***

- Never
- Hardly ever
- A few times
- Many times
- Almost always
- Always

***6. I feel less energetic during the day***

- Never
- Hardly ever
- A few times
- Many times
- Almost always
- Always

***7. I feel uncomfortable with changes in my body***

- Never
- Hardly ever
- A few times
- Many times
- Almost always
- Always

#### Psychological

***8. I feel more irritable than usual***

- Never
- Hardly ever
- A few times
- Many times
- Almost always
- Always

***9. I feel more anxious or tense***

- Never
- Hardly ever
- A few times
- Many times
- Almost always
- Always

***10. I feel sad, depressed, or low in mood***

- Never
- Hardly ever
- A few times
- Many times
- Almost always
- Always

***11. I find it difficult to concentrate or remember things***

- Never
- Hardly ever
- A few times
- Many times
- Almost always
- Always

***12. I feel more emotionally sensitive or have more mood swings than before***

- Never
- Hardly ever
- A few times
- Many times
- Almost always
- Always

#### Sexuality

***13. I have less interest in sexual activity***

- Never
- Hardly ever
- A few times
- Many times
- Almost always
- Always

***14. I feel less sexual satisfaction***

- Never
- Hardly ever
- A few times
- Many times
- Almost always
- Always

***15. I feel discomfort during sexual activity***

Never
Hardly ever
A few times
Many times
Almost always
Always

#### Couple Relationship

***16. I feel less satisfied with my relationship***

Never
Hardly ever
A few times
Many times
Almost always
Always

***17. I feel less emotionally connected with my partner***

Never
Hardly ever
A few times
Many times
Almost always
Always

**Scoring instructions:** Each item was scored from 0 to 5: 0 = Never; 1 = Hardly ever; 2 = A few times; 3 = Many times; 4 = Almost always; and 5 = Always. The 17 item scores were summed to calculate an operational total score ranging from 0 to 85. Higher scores indicated that symptoms or concerns occurred more frequently. No items were reverse-scored.

Domain scores were calculated by summing the items in each domain: Menopause & Health (items 1-7; range 0-35), Psychological (items 8-12; range 0-25), Sexuality (items 13-15; range 0-15), and Couple Relationship (items 16-17; range 0-10). For graphs showing mean item scores, each domain total was divided by the number of completed items in that domain; mean domain scores ranged from 0 to 5.

When at least 80% of the items were completed, the score was prorated using the mean of the completed items multiplied by the number of items in the scale or domain. Assessments with fewer than 80% of the relevant items completed were treated as missing. The results were described as scores from the modified 17-item operational questionnaire**,** because the supplied form contained 17 items and did not match the validated 16-item Cervantes Short Form.

### Wellness Check-in Scale — Baseline

Instructions: Please read each statement carefully and decide how much that symptom or feeling has bothered you. For each item, enter the number that best describes your experience. Please try to answer all questions.

Response scale for all items: select one value from 0 to 10. 0 = Not at all; 10 = Extremely.

#### Sleep & Energy

***1. How would you rate your overall sleep quality in the past 7 days?***
Select one value: 0 1 2 3 4 5 6 7 8 9 10

***2. How rested do you feel when you wake up?***
Select one value: 0 1 2 3 4 5 6 7 8 9 10

***3. How would you rate your overall daytime energy?***
Select one value: 0 1 2 3 4 5 6 7 8 9 10

***4. How often did night sweats or temperature discomfort wake you during the night in the past 7 days?***
Select one value: 0 1 2 3 4 5 6 7 8 9 10

#### Mood & Stress

***5. How would you rate your overall mood in the past 7 days?***
Select one value: 0 1 2 3 4 5 6 7 8 9 10

***6. How stressed have you felt in the past 7 days?***
Select one value: 0 1 2 3 4 5 6 7 8 9 10

***7. How confident did you feel managing your day-to-day responsibilities in the past 7 days?***
Select one value: 0 1 2 3 4 5 6 7 8 9 10

#### Gut-Hormone Axis or GI Symptoms

***8. How often did you experience bloating or digestive discomfort?***
Select one value: 0 1 2 3 4 5 6 7 8 9 10

***9. How regular were your bowel movements?***
Select one value: 0 1 2 3 4 5 6 7 8 9 10

***10. How would you rate your overall gut comfort in the past 7 days?***
Select one value: 0 1 2 3 4 5 6 7 8 9 10

***11. How intense did hot flashes or temperature swings feel when they occurred?***
Select one value: 0 1 2 3 4 5 6 7 8 9 10

#### Vaginal Health

***12. To what extent have you noticed vaginal dryness over the past 7 days?***
Select one value: 0 1 2 3 4 5 6 7 8 9 10

***13. How comfortable do you feel during intimate activity?***
Select one value: 0 1 2 3 4 5 6 7 8 9 10

### Wellness Check-in Scale — Follow-up (Weeks 2 and 4)

Instructions: Please read each statement carefully and decide how much that symptom or feeling has bothered you. For each item, enter the number that best describes your experience. Please try to answer all questions.

Response scale for all items: select one value from 0 to 10. 0 = Not at all; 10 = Extremely.

#### Sleep & Energy

***3. How would you rate your overall sleep quality in the past 7 days?***
Select one value: 0 1 2 3 4 5 6 7 8 9 10

***4. How rested do you feel when you wake up?***
Select one value: 0 1 2 3 4 5 6 7 8 9 10

***5. How would you rate your overall daytime energy?***
Select one value: 0 1 2 3 4 5 6 7 8 9 10

***6. How often did night sweats or temperature discomfort wake you during the night in the past 7 days?***
Select one value: 0 1 2 3 4 5 6 7 8 9 10

#### Mood & Stress

***7. How would you rate your overall mood in the past 7 days?***
Select one value: 0 1 2 3 4 5 6 7 8 9 10

***8. How stressed have you felt in the past 7 days?***
Select one value: 0 1 2 3 4 5 6 7 8 9 10

***9. How confident did you feel managing your day-to-day responsibilities in the past 7 days?***
Select one value: 0 1 2 3 4 5 6 7 8 9 10

#### Gut-Hormone Axis or GI Symptoms

***10. How often did you experience bloating or digestive discomfort?***
Select one value: 0 1 2 3 4 5 6 7 8 9 10

***11. How regular were your bowel movements?***
Select one value: 0 1 2 3 4 5 6 7 8 9 10

***12. How would you rate your overall gut comfort in the past 7 days?***
Select one value: 0 1 2 3 4 5 6 7 8 9 10

***13. How intense did hot flashes or temperature swings feel when they occurred?***
Select one value: 0 1 2 3 4 5 6 7 8 9 10

#### Vaginal Health

***14. To what extent have you noticed vaginal dryness over the past 7 days?***
Select one value: 0 1 2 3 4 5 6 7 8 9 10

***15. How comfortable do you feel during intimate activity?***
Select one value: 0 1 2 3 4 5 6 7 8 9 10

#### Daily Activity Interference

***16. To what extent did perimenopause-related symptoms interfere with your ability to enjoy your day-to-day life?***
Select one value: 0 1 2 3 4 5 6 7 8 9 10

***17. How much control did you feel you had over your perimenopause-related symptoms?***
Select one value: 0 1 2 3 4 5 6 7 8 9 10

**Scoring Instructions:** Each item was scored on a scale from 0 to 10. To ensure that higher scores consistently reflected better reported wellness, positively worded items retained their recorded scores, while negatively worded items were reverse-scored using the formula: harmonized score = 10 − recorded score.

For the baseline questionnaire, items 4, 6, 8, 11, and 12 were reverse-scored. For the follow-up questionnaire, items 6, 8, 10, 13, 14, and 16 were reverse-scored. All remaining items retained their recorded scores.

Domain scores were calculated as the mean of the harmonized responses within each domain: Sleep & Energy, Mood & Stress, Gut-Hormone Axis or GI Symptoms, and Vaginal Health. The follow-up questionnaire additionally assessed Daily Activity Interference. Overall wellness scores were calculated as the mean of the available harmonized item scores for each questionnaire version. Domain and overall scores ranged from 0 to 10, with higher scores indicating better reported wellness.

Scores were calculated when at least 80% of the relevant items were completed, with prorating applied where appropriate. Assessments with fewer than 80% of the relevant items completed were treated as missing. Because the baseline and follow-up forms differed in item composition, comparisons over time were restricted to corresponding items and domains rather than treating the two questionnaire totals as directly equivalent.

### Daily Compliance and AE Check-in Form

#### Study Product Compliance

***Did you take your 2 capsules of the study product today?***

Yes, I took both capsules

I took only one capsule

No, I did not take any

#### Adverse Events

***Do you have any adverse events to report?***

If yes, please list each event and the date it occurred:

#### Medication, Supplement, or Vaccine Changes

***Do you have any changes in medications, supplements, or vaccines to report?***

If yes, please list each change and the date of the change:

**Scoring instructions:** This form did not produce a questionnaire score. Daily compliance was calculated as the number of doses taken divided by the number of doses expected, multiplied by 100. A day on which both capsules were taken counted as a compliant daily dose; a day on which one or no capsules were taken did not count as a fully compliant day. Participant-level compliance was calculated across the applicable study period as the number of compliant daily doses divided by the number of expected daily doses, multiplied by 100.

Adverse events were summarized descriptively by treatment group, including the event and occurrence date, and severity and relationship to study product when those data were available. Medication, supplement, or vaccine changes were also recorded descriptively and were not included in the compliance score.

### Sample Collection Instructions

After providing consent, you will have the opportunity to review the instructions or schedule a call with the study team. Once this is completed, you will receive a package containing the information and materials needed to complete your baseline biological sample collections. The study product will be sent in a separate package. When you are close to completing the study, you will receive end-of-study sample collection kits containing the same materials as the baseline sample collection kits.

#### Sample Collection Kit Contents

- One stool collection kit
- One vaginal swab kit
- Shipment packaging materials with return labels
- One instruction sheet for reference

#### Study Product Package

One or two bottles of study product.

#### Storage and Return Shipping

There are no special storage requirements for the kits. You can keep them at room temperature until you are ready to collect your samples. After collecting your biological samples, store them at room temperature, out of reach of children and away from food. For convenience, place them in the biohazard bag right away so they are ready for return shipment.

After collecting your biological samples, use the prepaid return label included in the kit to ship them back. Follow the instructions inside the box, package your samples securely, and drop the package off for return shipping.

#### Questions

If you have questions at any point, please contact the study team:

clinical@ablebiolabs.com

+1 (617) 634-3675
